# Durability of survival benefit with daraxonrasib in metastatic pancreatic cancer: a secondary analysis of the RASolute 302 trial

**DOI:** 10.64898/2026.12.23.26370869

**Authors:** Francesco Barone-Adesi

**Affiliations:** Department of Sustainable Development and Ecological Transition, University of Eastern Piedmont, Italy

## Abstract

Results of the phase III randomized RASolute 302 trial showed substantial improvements with daraxonrasib compared with standard chemotherapy in both progression-free survival (PFS) and overall survival (OS) among patients with metastatic pancreatic ductal adenocarcinoma. Using publicly available data, we reconstructed individual patient data from the trial and conducted a secondary analysis to characterize the temporal dynamics of the treatment benefits. Evidence of a violation of the proportional hazards assumption was observed for both PFS (P = .0014) and OS (P = .0050). A clear attenuation of the relative benefit was observed after 4 and 8 months from randomization for PFS and OS, respectively, with hazard ratio estimates approaching unity during later follow-up. The difference in restricted mean survival time (RMST) for OS between the two treatment arms was 3.06 months (95% CI, 1.94–4.18) at 18 months of follow-up. These exploratory findings suggest that the medium- and long-term relative benefits associated with daraxonrasib may be less pronounced than initially anticipated. Analyses using the original individual patient data would be useful to assess the robustness of our results and further characterize the durability of the benefit associated with daraxonrasib.

## Introduction

Daraxonrasib is a new RAS(ON) multiselective inhibitor that recently showed a remarkable survival benefit as a second-line treatment in patients with metastatic pancreatic ductal adenocarcinoma (mPDAC). Interim results of the phase III randomized RASolute 302 trial, published in May 2026, showed substantial improvements with daraxonrasib compared with standard chemotherapy in both progression-free survival (PFS; hazard ratio [HR], 0.49; 95% confidence interval [CI], 0.38–0.64) and overall survival (OS; HR, 0.40; 95% CI, 0.30–0.53) in the intention-to-treat population. Also, median PFS and OS were approximately doubled in the daraxonrasib arm compared with the control arm (7.2 vs 3.6 months and 13.2 vs 6.7 months, respectively) [O’Reilly, 2026]. These findings generated considerable enthusiasm and prompted expedited regulatory evaluation, both in the US and Europe. A subsequent regulatory assessment by the European Medicines Agency (EMA) in October 2026, which included updated OS data, confirmed a substantial survival benefit [EMA Assessment report, 2026]. On the other hand, several authors have highlighted potential limitations of the RASolute 302 trial, including the relatively short follow-up, its open-label design, possible informative censoring, and concerns regarding treatment in the control arm [Ko, 2026; Orsi and Reni, 2026; Ranganathan and Olivier, 2026]. Moreover, little attention appears to have been devoted, either in the original trial publication or in the publicly available regulatory assessments, to the proportional hazards assumption and the temporal pattern of the relative treatment effect. The common use of a single HR to summarize the relative effect of a treatment implicitly assumes that such an effect does not change over time. When this assumption is violated, a single HR may obscure clinically relevant information about the temporal pattern and durability of the treatment benefit [Huang, 2022]. For this reason, we conducted a secondary analysis of publicly available survival data from the RASolute 302 trial to characterize the temporal dynamics of the treatment benefits associated with daraxonrasib.

## Methods

Individual patient data (IPD) were reconstructed from the Kaplan–Meier curves for the intention-to-treat population reported in the Summary of Product Characteristics (SmPC) for daraxonrasib, published by the EMA [EMA SmPC, 2026]. Curve coordinates were extracted directly from vector-based PDF figures, and IPD were reconstructed separately for each treatment arm using the Stata command ipdfc [Wei and Royston, 2017], incorporating the published numbers at risk. The most recent publicly available data cut-offs were used for OS (June 15, 2026) and PFS (February 10, 2026). The accuracy of the reconstructed data was assessed by comparison with published survival estimates, numbers at risk, event counts, and, where available, unstratified HRs. The proportional hazards assumption was assessed over the entire available follow-up through graphical examination of log cumulative hazard functions and scaled Schoenfeld residuals and using the Grambsch–Therneau test [Grambsch and Therneau, 1994]. HRs and their 95% CIs were estimated using unstratified Cox regression, applying Efron’s method for handling tied event times. Interval-specific HRs were estimated using separate models fitted within consecutive, non-overlapping 2-month intervals, restricting each analysis to patients still at risk at the beginning of the interval and administratively censoring follow-up at its end. For OS, all follow-up beyond month 10 was pooled into a single interval because of the sparsity of events. The corresponding HR for PFS could not be estimated because no further events occurred in the control arm.

As a complementary analysis, we also used a sliding-window approach. Cox models were fitted within overlapping 2-month windows shifted forward in 5-day increments, provided that at least one event occurred in each treatment arm. HRs and pointwise 95% CIs were plotted at the midpoint of each window. Finally, to quantify the mean gain in overall survival over progressively longer follow-up periods, we estimated the difference in restricted mean survival time (RMST) between the two treatment arms. RMST was estimated nonparametrically using the Stata command stci, at progressively longer time horizons in 0.1-month increments. Pointwise 95% CIs for RMST differences were calculated using the Wald method.

RMST was estimated up to the maximum common observed follow-up of 18 months, without extrapolation. All statistical analyses were performed using Stata, version 19 (StataCorp LLC, College Station, TX, USA).

## Results

The reconstructed data closely reproduced the published survival curves and aggregate trial results. Evidence of non-proportional hazards was observed for both PFS (P = .0014) and OS (P = .0050) over the entire available follow-up. For PFS, a marked relative benefit was observed during the first 4 months after randomization (HR, 0.43; 95% CI, 0.28–0.64 during the 0–2-month interval; HR, 0.38; 95% CI, 0.24–0.61 during the 2–4-month interval) (Figure 1). Thereafter, HR estimates were close to unity (HR, 0.95; 95% CI, 0.49–1.82 during the 4–6-month interval; HR, 1.10; 95% CI, 0.44–2.74 during the 6–8-month interval; HR, 1.16; 95% CI, 0.24–5.60 during the 8–10-month interval), with increasing uncertainty during later follow-up. For OS, HR estimates remained remarkably consistent during the first 8 months, ranging from 0.41 to 0.44 across consecutive 2-month intervals (Figure 1). The relative benefit subsequently attenuated, with HR estimates of 0.71 (95% CI, 0.38–1.33) during the 8–10 month interval and 1.12 (95% CI, 0.56–2.22) beyond 10 months. Similar temporal patterns were observed in the sliding-window analysis (Figure 2).

**Figure 1.**
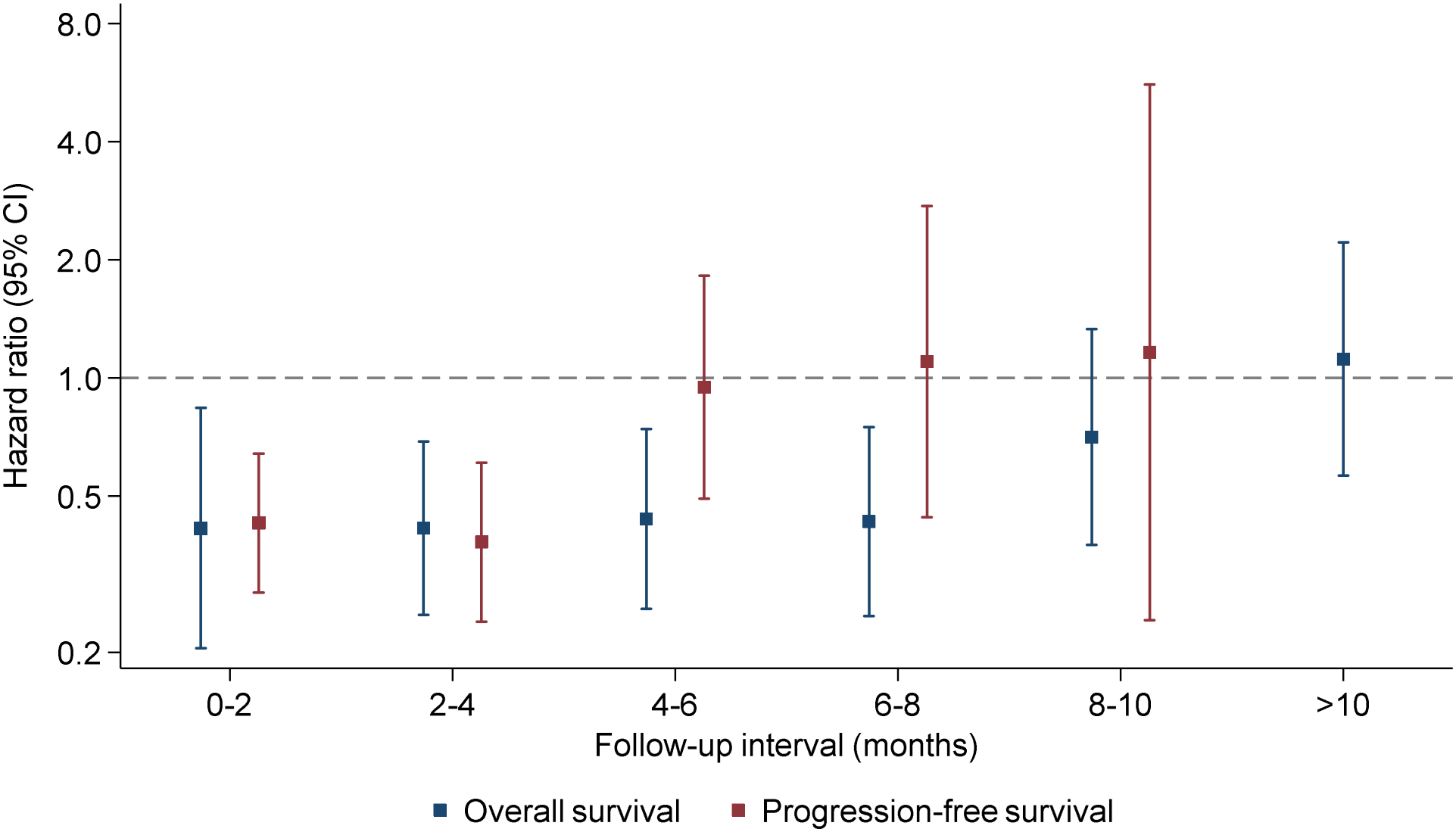
Interval-specific hazard ratios for overall and progression-free survival in the RASolute 302 trial: piecewise Cox analysis.

**Figure 2.**
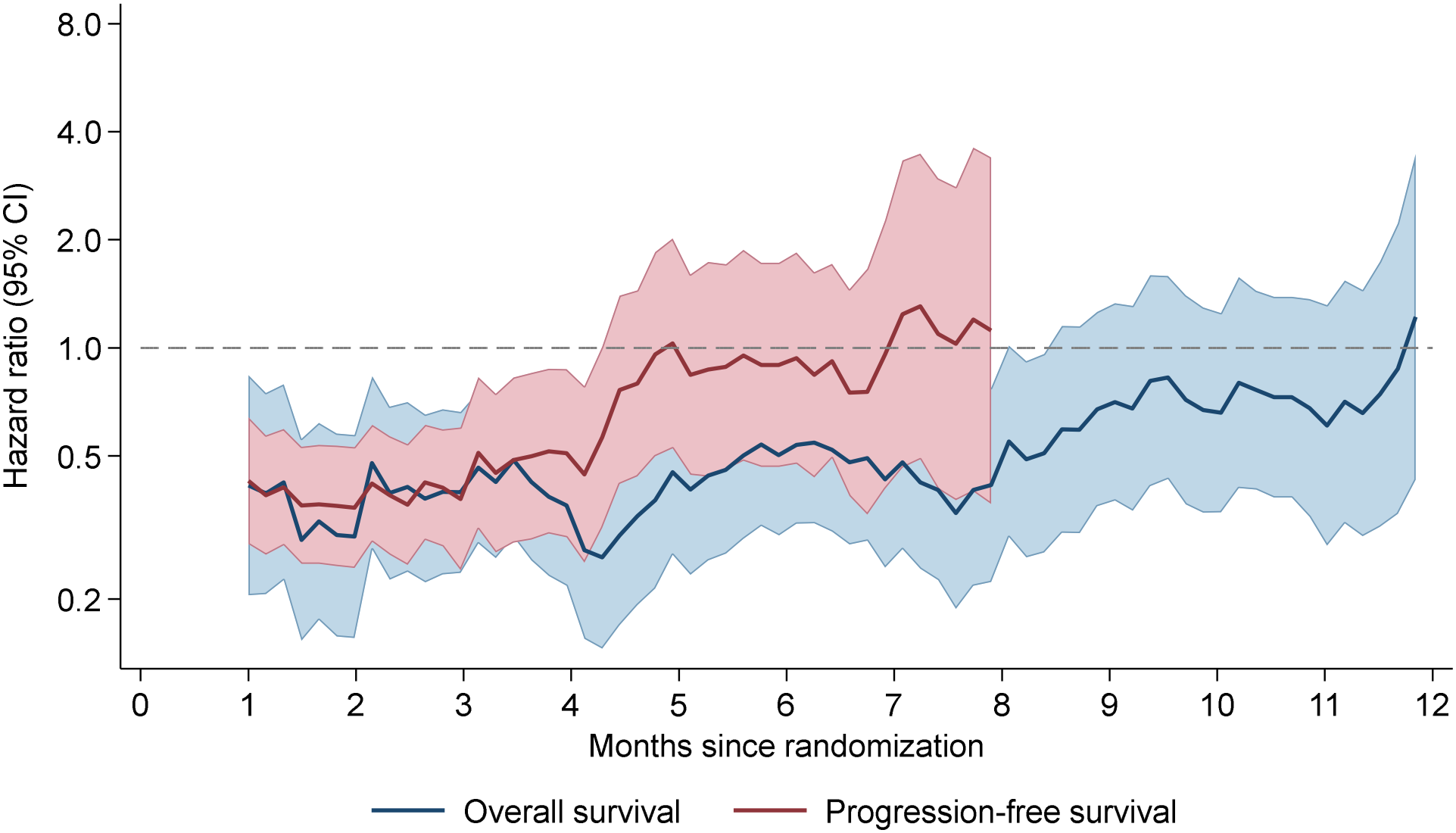
Time-varying hazard ratios for overall and progression-free survival in the RASolute 302 trial: sliding-window Cox analysis.

The difference in RMST increased at an accelerating rate during the early months of follow-up, reaching 2.22 months (95% CI, 1.55–2.90) at 12 months. The rate of accumulation of absolute survival benefit subsequently decreased (Figure 3). At 15 and 18 months, the differences in RMST were 2.77 months (95% CI, 1.89–3.65) and 3.06 months (95% CI, 1.94–4.18), respectively. Estimates at these later horizons were supported by progressively fewer patients at risk.

**Figure 3.**
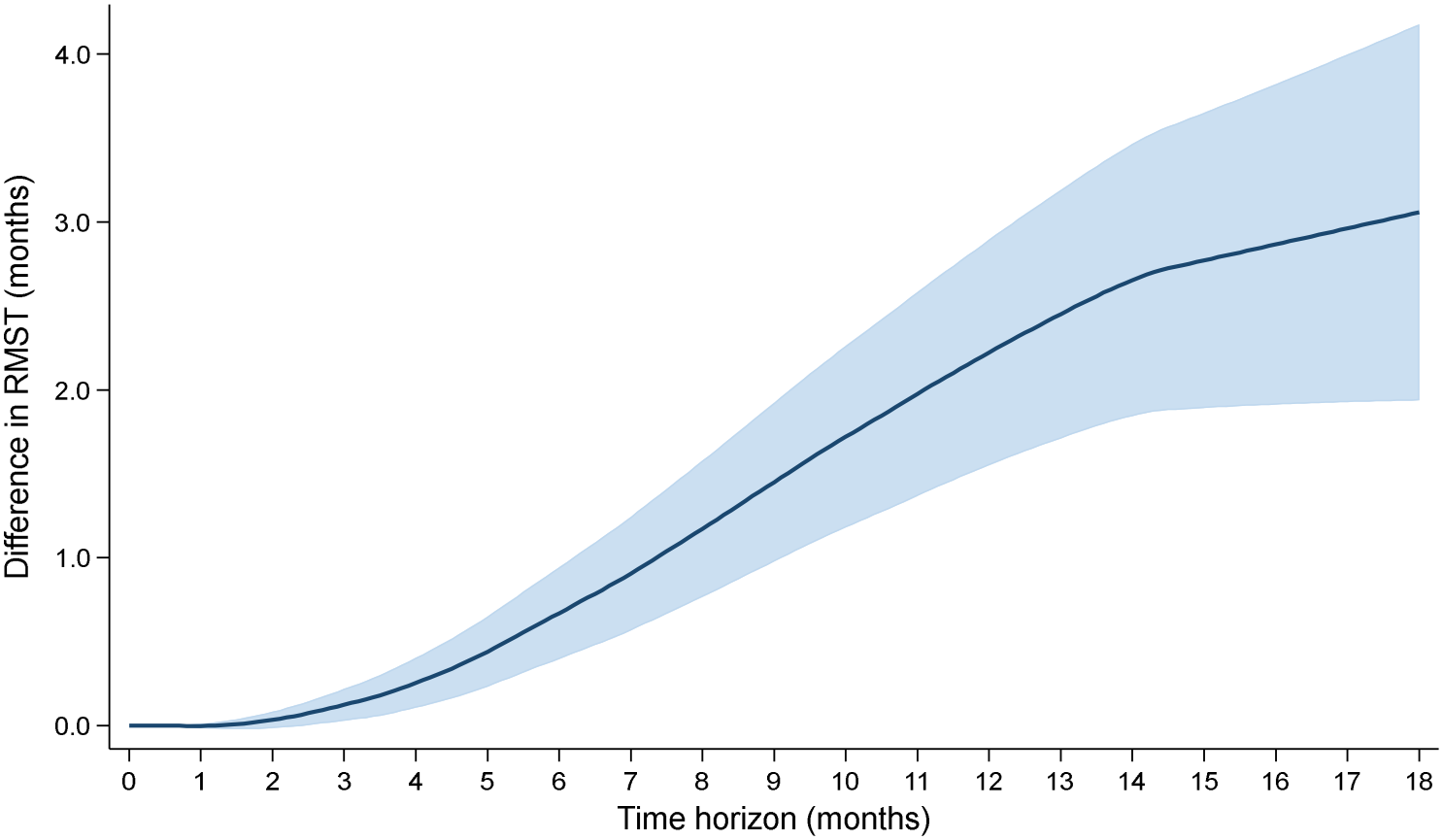
Accumulation of absolute survival benefit with increasing time horizons in the RASolute 302 trial.

## Discussion

These findings suggest that the substantial relative survival benefits reported in the RASolute 302 trial were time-dependent, with marked attenuation over the follow-up. The extent to which this phenomenon can be attributed to acquired tumor resistance, differential depletion of susceptible patients, or potential methodological limitations of the trial remains to be elucidated. Overall, these results suggest that the medium- and long-term relative benefits associated with daraxonrasib may be less pronounced than initially anticipated. The mean survival gain over the first 18 months was approximately 3 months. Whether this gain will increase substantially with longer follow-up remains uncertain.

The main limitation of the present analysis is that it is based on reconstructed data, and its findings should therefore be considered exploratory. Analyses using the original individual patient data, accounting for the randomization stratification factors, would be useful to assess the robustness of these findings and further characterize the durability of the benefit associated with daraxonrasib. Our results also highlight the importance of investigating potentially time-varying treatment effects in future evaluations of daraxonrasib, including the ongoing RASolute 303 trial in the first-line treatment of metastatic PDAC [ClinicalTrials.gov, 2026].

## Data Availability

The source survival curves and aggregate trial results are publicly available through the European Medicines Agency (EMA). The reconstructed datasets and statistical code are available from the corresponding author upon reasonable request.

## Notes

### Competing Interest Statement

The authors have declared no competing interest.

### Author Declarations

This study was based exclusively on publicly available aggregate data. No original individual patient data were accessed. Ethics committee approval and informed consent were therefore not required.

